# Stigma, gender and awareness of differentiated service delivery in relation to antiretroviral therapy adherence among people living with HIV in Addis Ababa, Ethiopia: a cross-sectional study

**DOI:** 10.64898/2026.12.14.26370492

**Authors:** Ayehu Mekonnen Belay, Hulisani Matakanye, Mokgadi C. Matlakala

## Abstract

**Background:** Ethiopia has expanded access to antiretroviral therapy (ART), yet suboptimal adherence continues to slow progress towards the Joint United Nations Programme on HIV/AIDS (UNAIDS) 95-95-95 targets. Differentiated service delivery (DSD) models were introduced to make HIV care more client-centred, but little is known about adherence barriers and awareness of DSD in urban Ethiopia. We assessed barriers to ART adherence, awareness of DSD options and factors associated with optimal adherence among people living with HIV in Addis Ababa.

**Methods:** We conducted a facility-based cross-sectional survey from August to December 2024 in eight public health centres in four sub-cities of Addis Ababa. Adults on ART for at least 12 months were selected by systematic random sampling with proportional allocation and completed a pretested, self-administered questionnaire. Optimal adherence was defined as never having missed a dose. Bivariate and multivariable logistic regression were used.

**Results:** All 383 eligible participants responded; 58.5% were female. Optimal adherence was reported by 81.5%, yet 85.6% reported challenges in starting or continuing ART, most often fear of stigma. A third (34.2%) reported difficulties accessing care, mainly long waiting times (21.7%). HIV-related stigma had been experienced by 39.7%. Only 25.6% were aware of DSD options, although three-quarters of those aware rated them better than conventional care. After adjustment, female gender (adjusted odds ratio [AOR] 0.47, 95% confidence interval [CI] 0.26 to 0.84) and experienced stigma (AOR 0.39, 95% CI 0.23 to 0.69) were independently associated with lower odds of optimal adherence.

**Conclusions:** Although self-reported adherence was high, experienced stigma and female gender were associated with lower odds of optimal adherence, and most participants were unaware of DSD options. Integrating stigma reduction and gender-responsive adherence support into routine ART care, and ensuring that every eligible client is told about DSD options, could help close remaining gaps towards the 95-95-95 targets.

## Introduction

Despite substantial progress in expanding access to antiretroviral therapy (ART), HIV remains a major public health challenge globally and in sub-Saharan Africa [1]. Ethiopia has made considerable gains in scaling up HIV prevention, treatment and care, yet suboptimal adherence and gaps in retention in care continue to hinder viral suppression and progress towards the Joint United Nations Programme on HIV/AIDS (UNAIDS) 95-95-95 targets [1,2]. Sustained adherence is essential to reduce HIV-related morbidity and mortality and to prevent onward transmission.

Addis Ababa is home to an estimated 105 920 people living with HIV (PLHIV), about one in six of all PLHIV in Ethiopia [3], and adult HIV prevalence in urban Ethiopia was 3.0% in the 2017–2018 Ethiopia Population-based HIV Impact Assessment [4]. The city is therefore an important setting in which to understand barriers to adherence. Studies from sub-Saharan Africa have shown that HIV-related stigma [5] and the cost of travelling to clinics [6] undermine adherence and continuity of care.

Differentiated service delivery (DSD) models, such as multi-month dispensing, appointment spacing and community-based refills, were introduced to simplify HIV care, reduce unnecessary facility visits and tailor services to the needs of different groups of clients [7,8]. Stable clients value the reduced visit frequency and convenience these models offer [9]. In Ethiopia, however, uptake of DSD models has remained below programme expectations [10,11], and barriers to their implementation in Africa operate at client, provider and health-system levels [12]. Little is known about how aware PLHIV in Addis Ababa are of these options, or how adherence barriers are distributed among them.

This study was guided by the Health Belief Model (HBM), which explains health behaviour through perceived barriers, benefits and cues to action [13], and by the Theory of Planned Behaviour (TPB), which adds subjective norms and perceived behavioural control [14]. It aimed to assess barriers to ART adherence, awareness of DSD options and factors associated with optimal adherence among PLHIV in Addis Ababa, Ethiopia.

## Materials and methods

### Study design

A facility-based cross-sectional survey was conducted from 15 August to 15 December 2024. The survey formed the quantitative phase of an exploratory sequential mixed-methods study; its questionnaire was informed by an earlier qualitative phase with PLHIV, healthcare providers and programme coordinators. The study is reported in accordance with the Strengthening the Reporting of Observational Studies in Epidemiology (STROBE) guidelines [15] (S1 Checklist).

### Study setting

The study was conducted in Addis Ababa, the capital of Ethiopia. Four of the city’s 11 sub-cities (Addis Ketema, Kirkos, Bole and Gulele) were purposively selected because District Health Information Software 2 (DHIS2) data showed them to have the largest numbers of PLHIV receiving ART. In each, two public health centres that had provided ART continuously for at least 12 months were then chosen by simple random sampling, giving eight facilities: Addis Ketema and Felege Melese (Addis Ketema), Kirkos and Gotera (Kirkos), Bole 17 and Bole 17/20 (Bole), and Selam and Hidase (Gulele). Together the eight facilities served 7 739 PLHIV on ART in 2024.

### Participants

Eligible participants were adults aged 18 years or older with documented enrolment in ART at one of the eight health centres, who had been on continuous ART for at least 12 months and who provided written informed consent. Individuals who were acutely ill or cognitively unable to consent, who were attending only for HIV diagnosis or ART initiation, or who had been on ART for less than 12 months were excluded.

### Sample size and sampling

The sample size was calculated using Cochran’s formula for a single proportion with a finite population correction [16], assuming a proportion of 0.5, a 95% confidence level and a 5% margin of error, with a population of 105 920 PLHIV in Addis Ababa [3]. This gave a sample of 383. The sample was allocated to the eight health centres in proportion to their ART caseloads, and participants were selected by systematic random sampling from ART registers ordered by enrolment date (sampling interval approximately 20, with a random start in each facility). If a selected individual was unavailable or declined, the next record at the same interval was approached.

### Data collection

Data were collected using a structured, self-administered questionnaire of 25 items in eight sections: socio-demographic characteristics, health-related background, structural and service-related barriers, psychosocial and stigma-related barriers, awareness of DSD options, motivators and reasons for non-adherence, the patient–provider relationship, and suggestions for service improvement. Domains were informed by the qualitative phase and by HBM and TPB constructs. The questionnaire was prepared in English, translated into Amharic and back-translated, and pretested with 10 PLHIV at two health centres outside the sampling frame. A five-member expert panel assessed content validity (item-level content validity index 0.92 to 1.00; scale-level 0.96), and Cronbach’s alpha for multi-item scales ranged from 0.81 to 0.91 (S1 File).

Four research assistants, each holding a Master of Public Health degree in epidemiology and with two years of field experience, received one day of training before fieldwork began. At each facility, the ART clinic focal person introduced the study during routine clinic sessions, and a research assistant invited eligible clients to a private room, explained the study and obtained written informed consent (or a witnessed thumbprint) before the questionnaire was self-administered in private. Research assistants rather than clinic staff distributed and collected questionnaires to reduce social desirability bias.

### Variables

The outcome was optimal ART adherence, defined as never having missed a dose of ART (self-reported). Explanatory variables were gender, age, educational level, occupation, experience of HIV-related stigma, challenges in accessing HIV care, awareness of DSD options, rating of the patient–provider relationship and rating of the accessibility of the HIV care facility.

### Statistical analysis

Questionnaires were coded and double-entered into Microsoft Excel by two independent data clerks, then imported into IBM SPSS Statistics version 30 [17] for cleaning and analysis. One participant did not answer the question on access challenges and was excluded from analyses involving that variable; there were no other missing data on the analysed variables.

Descriptive statistics were used to summarise participant characteristics and barriers. Bivariate logistic regression was used to estimate crude odds ratios (COR) for the association between each explanatory variable and optimal adherence; variables with p<0.05 were entered simultaneously into a multivariable logistic regression model to estimate adjusted odds ratios (AOR) with 95% confidence intervals (CI). Multicollinearity among the variables in the final model was checked using variance inflation factors. All tests were two-tailed with a significance level of 0.05.

### Ethics statement

The study was approved by the College of Human Sciences Research Ethics Review Committee of the University of South Africa (NHREC registration number Rec-240816-052; approval reference 64097102_CREC_CHS_2024) and by the Addis Ababa City Administration Health Bureau (reference A/A/H/14521/227). Permission was obtained from the management of each health centre. All participants gave written informed consent, or a thumbprint witnessed by an impartial person for those unable to write, before taking part. Participation was voluntary, and participants were told that declining or withdrawing would not affect their care. No names or other personal identifiers were recorded; questionnaires carried only a study code.

## Results

### Participant characteristics

All 383 eligible clients approached completed the questionnaire (response rate 100%). Most participants were female (58.5%) and aged 30–49 years (65.8%). Married participants formed the largest group (37.3%), and 39.2% were divorced or widowed. Most had at least secondary education (59.8%), and 72.1% were employed or self-employed (Table 1).

**Table 1.** Socio-demographic characteristics of participants (N = 383).

| **Characteristic** | **n** | **%** |
|---|---|---|
| *Age (years)* |  |  |
| 18–19 | 13 | 3.4 |
| 20–29 | 72 | 18.8 |
| 30–39 | 141 | 36.8 |
| 40–49 | 111 | 29.0 |
| ≥50 | 46 | 12.0 |
| *Gender* |  |  |
| Female | 224 | 58.5 |
| Male | 159 | 41.5 |
| *Marital status* |  |  |
| Married | 143 | 37.3 |
| Never married | 90 | 23.5 |
| Divorced | 78 | 20.4 |
| Widowed | 72 | 18.8 |
| *Educational level* |  |  |
| No formal education | 33 | 8.6 |
| Can read and write only | 24 | 6.3 |
| Primary | 97 | 25.3 |
| Secondary | 160 | 41.8 |
| Tertiary (college or university) | 69 | 18.0 |
| *Occupation* |  |  |
| Self-employed | 143 | 37.3 |
| Employed | 133 | 34.7 |
| Unemployed | 95 | 24.8 |
| Student | 12 | 3.1 |

### Access barriers, treatment challenges and missed doses

Most participants (65.5%) reported no difficulty accessing HIV care, while 34.2% reported at least one barrier, most often long waiting times (21.7%) and distance to the facility (7.0%). Separately, 85.6% (n = 328) reported having faced challenges in starting or continuing ART; among them, fear of stigma was by far the most common (69.8%), followed by financial difficulties (18.0%), lack of awareness about ART (14.6%) and side effects (13.4%). Overall, 81.5% (n = 312) had never missed a dose. Among the 71 participants who had, forgetting was the most common reason (49/71), followed by fear of stigma if seen taking medication (12/71) (Table 2).

**Table 2.** Access barriers, challenges in starting or continuing ART, and reasons for missed doses.

| **Variable** | **n** | **%** |
|---|---|---|
| *Challenges in accessing HIV care (N = 383)* |  |  |
| No challenges | 251 | 65.5 |
| At least one challenge | 131 | 34.2 |
| Long waiting times | 83 | 21.7 |
| Distance to the facility | 27 | 7.0 |
| Poor communication from providers | 7 | 1.8 |
| Inadequate staffing | 2 | 0.5 |
| Other challenges | 6 | 1.6 |
| Not sure | 6 | 1.6 |
| No response | 1 | 0.3 |
| *Challenges in starting or continuing ART (N = 383)* |  |  |
| Reported at least one challenge | 328 | 85.6 |
| *Type of challenge, among those reporting one (n = 328)<sup>a</sup>* |  |  |
| Fear of stigma | 229 | 69.8 |
| Financial difficulties | 59 | 18.0 |
| Lack of awareness about ART | 48 | 14.6 |
| Side effects of medication | 44 | 13.4 |
| Distance to healthcare facilities | 19 | 5.8 |
| Other | 2 | 0.6 |
| *Missed doses (N = 383)* |  |  |
| Never missed a dose | 312 | 81.5 |
| Ever missed a dose | 71 | 18.5 |
| *Reasons for missed doses, among those who missed (n = 71)<sup>a</sup>* |  |  |
| Forgot to take medication | 49 | 69.0 |
| Fear of stigma if seen taking medication | 12 | 16.9 |
| Side effects | 7 | 9.9 |
| Ran out of medication | 6 | 8.5 |
| Felt healthy and thought it unnecessary | 4 | 5.6 |
| Other | 2 | 2.8 |

<sup>a</sup> Participants could report more than one response, so percentages may sum to more than 100.

### Stigma, motivators and the patient–provider relationship

HIV-related stigma had been experienced by 39.7% of participants, and 35.8% (n = 137) reported that it had adversely affected their engagement with care: 18.3% said it reduced their motivation to attend appointments, 17.5% that it made them fear disclosing their HIV status and 15.7% that it made adherence more difficult. Social support from family and friends was the most frequently reported motivator for adherence (46.7%), followed by counselling from healthcare providers (33.9%). Most participants rated their relationship with providers as excellent or good (86.4%), and 81.2% reported that providers always or often listened to them and involved them in decisions (Table 3).

**Table 3.**
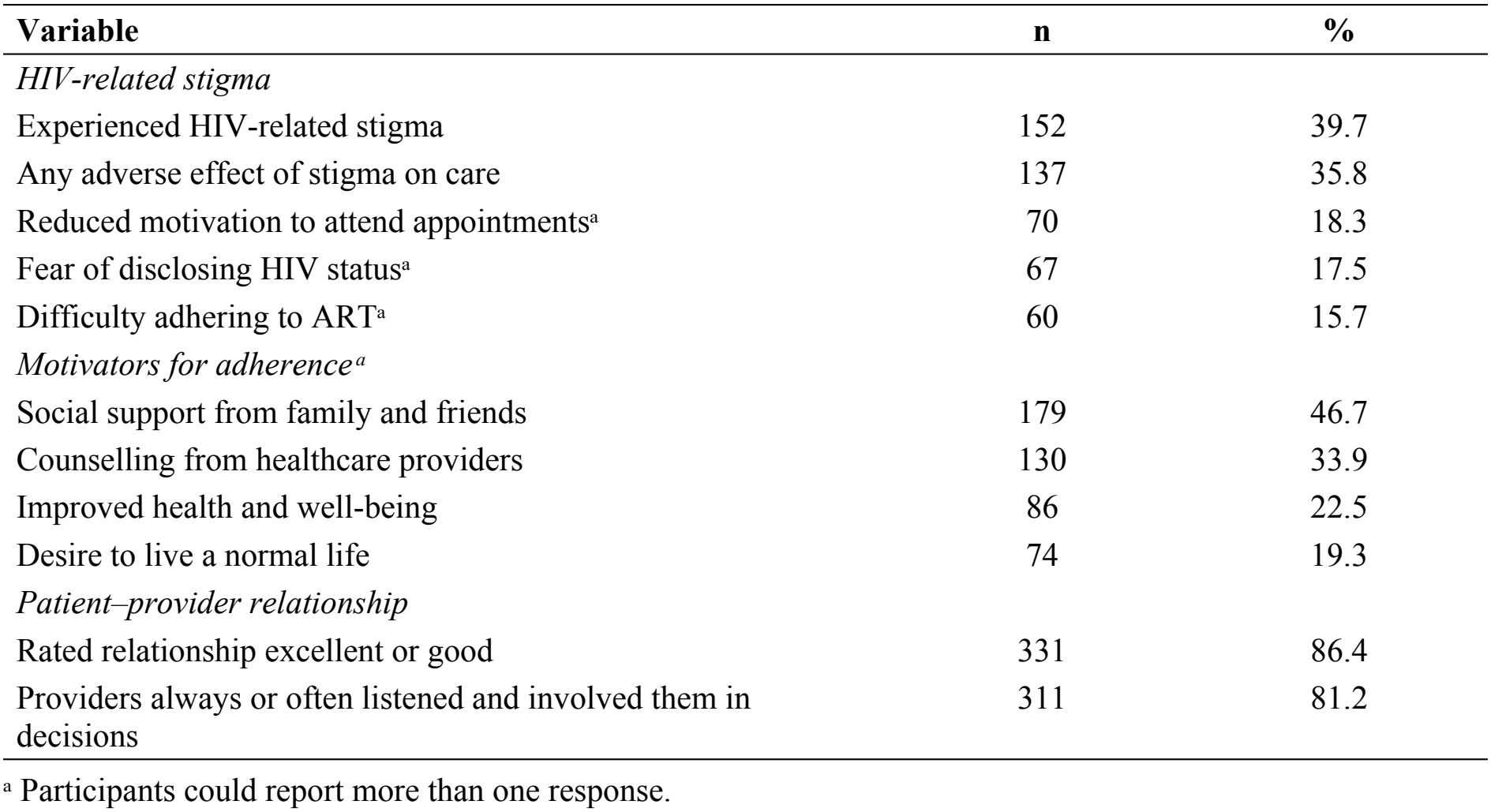
Stigma, motivators for adherence and the patient–provider relationship (N = 383).

| **Variable** | **n** | **%** |
|---|---|---|
| *HIV-related stigma* |  |  |
| Experienced HIV-related stigma | 152 | 39.7 |
| Any adverse effect of stigma on care | 137 | 35.8 |
| Reduced motivation to attend appointments<sup>a</sup> | 70 | 18.3 |
| Fear of disclosing HIV status<sup>a</sup> | 67 | 17.5 |
| Difficulty adhering to ART<sup>a</sup> | 60 | 15.7 |
| *Motivators for adherence<sup>a</sup>* |  |  |
| Social support from family and friends | 179 | 46.7 |
| Counselling from healthcare providers | 130 | 33.9 |
| Improved health and well-being | 86 | 22.5 |
| Desire to live a normal life | 74 | 19.3 |
| *Patient–provider relationship* |  |  |
| Rated relationship excellent or good | 331 | 86.4 |
| Providers always or often listened and involved them in decisions | 311 | 81.2 |

<sup>a</sup> Participants could report more than one response.

### Awareness of differentiated service delivery

Only 25.6% (n = 98) of participants were aware of any DSD option, such as multi-month dispensing, appointment spacing or community-based refills. Among those aware, most had learned of these options from healthcare providers (83.7%; 82/98), and three-quarters (75.5%; 74/98) rated DSD services better than conventional care. When asked how services could be improved, participants most often suggested increasing community awareness of DSD options (66.8%), improving medication availability (26.6%), reducing waiting times (24.3%), improving confidentiality and reducing stigma (21.4%), and strengthening patient–provider relationships (16.4%).

### Factors associated with optimal adherence

In the bivariate analysis, female gender (COR 0.49; 95% CI 0.28 to 0.86), experience of HIV-related stigma (COR 0.35; 95% CI 0.21 to 0.59), awareness of DSD options (COR 0.56; 95% CI 0.32 to 0.98) and challenges in accessing care (COR 0.53; 95% CI 0.31 to 0.89) were associated with lower odds of optimal adherence. Age, education, occupation, the patient– provider relationship and the rated accessibility of the facility were not significantly associated with adherence. After adjustment, female gender (AOR 0.47; 95% CI 0.26 to 0.84; p=0.011) and experience of stigma (AOR 0.39; 95% CI 0.23 to 0.69; p=0.001) remained independently associated with lower odds of optimal adherence, whereas awareness of DSD options (AOR 0.66; 95% CI 0.37 to 1.17; p=0.156) and access challenges (AOR 0.65; 95% CI 0.37 to 1.13; p=0.126) were no longer significant (Table 4). The multivariable model, fitted on 382 participants with complete data, was statistically significant (χ^2^ = 27.0, df = 4, p<0.001; Nagelkerke R^2^ = 0.111), and no variance inflation factor exceeded 1.1.

**Table 4.** Factors associated with optimal ART adherence: bivariate and multivariable logistic regression.

| **Variable** | **COR (95% CI)** | **p** | **AOR (95% CI)** | **p** |
|---|---|---|---|---|
| Female gender (vs male) | 0.49 (0.28 to 0.86) | 0.013 | 0.47 (0.26 to 0.84) | 0.011 |
| Experienced HIV-related stigma (yes vs no) | 0.35 (0.21 to 0.59) | <0.001 | 0.39 (0.23 to 0.69) | 0.001 |
| Aware of DSD options (yes vs no) | 0.56 (0.32 to 0.98) | 0.041 | 0.66 (0.37 to 1.17) | 0.156 |
| Age 30–39 years (vs other ages) | 0.94 (0.55 to 1.60) | 0.814 | — |  |
| Primary education or higher (vs none or read and write only) | 0.57 (0.25 to 1.32) | 0.192 | — |  |
| Employed or self-employed (vs student or unemployed) | 0.78 (0.43 to 1.41) | 0.407 | — |  |
| Challenges in accessing care (yes vs no)<sup>a</sup> | 0.53 (0.31 to 0.89) | 0.018 | 0.65 (0.37 to 1.13) | 0.126 |
| Patient–provider relationship rated excellent or good (vs lower ratings) | 0.53 (0.22 to 1.30) | 0.168 | — |  |
| Facility accessibility rated excellent or good (vs lower ratings) | 1.44 (0.85 to 2.45) | 0.175 | — |  |

Optimal adherence was defined as never having missed a dose (n = 312, 81.5%). Bivariate analyses used all 383 participants except where noted; the multivariable model included 382 participants with complete data. COR, crude odds ratio; AOR, adjusted odds ratio; CI, confidence interval; DSD, differentiated service delivery. Only variables with p<0.05 in the bivariate analysis were entered into the multivariable model. <sup>a</sup> n = 382 (one missing response).

## Discussion

This study found that self-reported adherence to ART among PLHIV attending public health centres in Addis Ababa was relatively high, with 81.5% never having missed a dose. Even so, most participants reported challenges in starting or continuing ART, predominantly fear of stigma; two in five had experienced HIV-related stigma, a third faced barriers to accessing care, and three-quarters were unaware of DSD options. After adjustment, female gender and experience of stigma were the only factors independently associated with lower odds of optimal adherence.

Stigma had the strongest association with suboptimal adherence: participants who had experienced it had less than half the odds of optimal adherence of those who had not (AOR 0.39), and fear of stigma was also the most common challenge in starting or continuing ART. This is consistent with a systematic review and meta-synthesis showing that HIV-related stigma compromises adherence by discouraging disclosure, deterring clinic attendance and leading people to take doses irregularly to avoid being seen [5]. In this sample, stigma reduced motivation to attend appointments for nearly one in five participants and made adherence more difficult for one in six. Within the HBM, these experiences function as perceived barriers that outweigh the perceived benefits of treatment, and within the TPB they reflect subjective norms that discourage open engagement with care [13,14]. Ethiopian national guidance already calls for stigma reduction and psychosocial support within HIV services [2]; these findings suggest that such support should be offered routinely rather than only on request.

Women had lower odds of optimal adherence than men. Studies of women living with HIV in Ethiopia and elsewhere in the region suggest why: in southern Ethiopia, depression, perceived stigma and marital circumstances were associated with poorer adherence among women [18]; in north-west Ethiopia, depression, poor social support and stigma predicted non-adherence among women living with HIV [19]; and in Mozambique, women’s treatment interruptions were linked to fear of partners’ reactions to disclosure and to economic dependence [20]. Because the present study was cross-sectional, it cannot show that gender itself causes poorer adherence. Gender is better understood as a marker of differing social circumstances, including household disclosure pressures, caregiving responsibilities and economic dependence, which may warrant gender-responsive adherence counselling.

Only a quarter of participants were aware of DSD options, yet most of those who were aware regarded these models as better than conventional care, and the most frequent suggestion for improvement was to raise awareness of them. This gap between low awareness and high acceptability among those aware suggests that limited information, rather than unwillingness, constrains the reach of DSD in this setting. It is consistent with Ethiopian evidence that uptake of community-based and multi-month DSD models remains below programme expectations [10,11], and with a scoping review that identified barriers to DSD implementation at client, provider and health-system levels [12]. Because most participants who were aware had learned of DSD from providers, routine and consistent provider communication about eligibility at each clinical review may be the most direct way to close the gap. The association between awareness and lower adherence in the bivariate analysis, which was not significant after adjustment, may reflect providers informing clients who were already struggling rather than any adverse effect of awareness; the cross-sectional design cannot distinguish these explanations.

Long waiting times and distance were the main access barriers. Access challenges were associated with poorer adherence in the bivariate analysis but not after adjustment, possibly because they overlapped with experience of stigma: 47.7% of participants who had experienced stigma reported access challenges, compared with 25.5% of those who had not. Although ART is free, the time and transport costs of frequent visits can impede adherence and access to care [6], and stable clients value the reduced visit frequency that DSD offers [9]. Wider awareness and use of DSD could therefore ease the access barriers reported here [7,8].

Social support and provider counselling were the most frequently reported motivators, and most participants rated their relationship with providers positively. Neither the patient–provider relationship nor the rated accessibility of the facility was associated with adherence in the regression analysis. This may reflect limited variation in these measures, since most participants rated both highly, and the use of single-item measures that may not capture the qualities of care that matter most for adherence.

### Strengths and limitations

Strengths of this study include systematic random sampling of participants with proportional allocation across eight facilities, a complete response rate and a questionnaire informed by qualitative work in the same setting and tested for validity and reliability. Several limitations should be considered. First, the cross-sectional design does not allow causal inference.

Second, adherence was self-reported and defined as never having missed a dose; this measure is subject to recall and social desirability bias, may overestimate adherence and was not validated against viral load or pharmacy records. Third, only stable clients who had been on ART for at least 12 months were included, so the findings may not apply to people who had not started ART or had disengaged from care, whose barriers may be more severe. Fourth, the study was limited to public health centres in four sub-cities of Addis Ababa and may not be generalisable to hospitals, private facilities or rural settings. Finally, the multivariable model explained a small proportion of the variation in adherence (Nagelkerke R^2^ = 0.111), indicating that important determinants, such as psychological distress, were not measured, and most explanatory variables were single questionnaire items.

## Conclusions

Self-reported adherence to ART among PLHIV in Addis Ababa was relatively high, but HIV-related stigma and female gender were independently associated with poorer adherence, and three-quarters of participants were unaware of DSD options. HIV programmes in Addis Ababa should integrate stigma reduction and psychosocial support into routine ART care, provide gender-responsive adherence counselling, and ensure that every eligible client is informed of the DSD options available to them. Longitudinal studies using objective adherence measures are needed to confirm these associations.

## Data Availability

All relevant data are within the manuscript and its Supporting Information files. The de-identified participant-level dataset and accompanying codebook underlying the findings reported in this study are provided as S1 Dataset.

## Acknowledgments

We thank the people living with HIV who took part in this study, the research assistants who collected the data, and the staff of the participating health centres. We also thank the Addis Ababa City Administration Health Bureau for permission to conduct the study.

## Supporting information

**S1 Checklist. STROBE checklist**. Checklist of items reported for cross-sectional studies, with the location of each item in the manuscript.

**S1 File. Study questionnaire (English version)**. Structured self-administered questionnaire used for data collection.

**S2 File. Study questionnaire (Amharic version)**. Amharic version of the questionnaire as administered to participants.

**S1 Dataset. De-identified participant-level dataset and codebook**. Minimal data set underlying the results reported in this study.

**S3 File. Author reflexivity statement**.

